# Investigating the Effects of Schizophrenia and Nicotine Use on Interoceptive Sensibility: Examining the Multi-Dimensional Assessment of Interoceptive Awareness

**DOI:** 10.64898/2026.12.09.26369683

**Authors:** Libby C. Tunison, Andrew R. Kittleson, Jillian G. Connolly, Kathryn Biernacki, Simon Vandekar, Julia Sheffield, Heather Burrell Ward

## Abstract

**Background:** Tobacco use is highly prevalent in schizophrenia and is a major risk factor for premature mortality. Yet, the high prevalence of nicotine use in schizophrenia remains incompletely understood. Interoception is impaired in individuals with psychosis and individuals who use nicotine, but it is unknown if there are additive impairments in interoception both from diagnosis and nicotine use. Given the well-known associations between interoception and emotion regulation, we hypothesized that impaired interoception may be associated with impaired emotion regulation. We therefore examined the effects of psychosis diagnosis and nicotine use and their interaction on interoception and emotion regulation using a factorial analysis.

**Methods:** Data was collected from 142 participants with and without psychotic disorders and with and without nicotine use. Participants were separated into four subgroups based on nicotine use and psychosis diagnosis. Measures of interoceptive sensibility (Multidimensional Assessment of Interoceptive Awareness-2), emotion regulation (Difficulties in Emotion Regulation Scale), substance use history, and psychiatric symptoms were collected. Linear models were used to determine effects of group and nicotine use, and the relationship between emotion regulation and interoceptive sensibility.

**Results:** The psychosis group reported lower Not Worrying domain scores than controls (*p*_adj_=0.0024). No interoceptive sensibility domain differed by nicotine use status. A significant interaction effect of nicotine use and group was identified for the interoceptive Self-Regulation domain (*p*_adj_=0.044). Five out of eight interoceptive domains were significantly related to emotion regulation difficulties (all *p*_adj_<0.05).

**Conclusions:** In individuals with psychosis, nicotine use is broadly associated with better interoceptive sensibility.

## Introduction

Within the schizophrenia population, nicotine use is highly prevalent, with about 60% of people with schizophrenia using nicotine (Chapman et al., 2009) as compared to about 13% of the general population (Grant et al., 2004). This is especially concerning as smoking is a major risk factor for premature mortality in schizophrenia due to its implications in multiple deadly health conditions (Olfson et al., 2015). There are no concrete explanations for this increased prevalence, though various hypotheses have been presented. One hypothesis is the “self-medication” hypothesis, positing that nicotine alleviates symptoms and may treat abnormal brain pathology in schizophrenia (Lucatch et al., 2018; Ward et al., 2022). Another hypothesis focuses on the idea that the neuropathology of schizophrenia causes increased vulnerability to addiction, as the drug reward and reinforcement circuits are altered (Chambers et al., 2001).

Considering the devastating consequences of nicotine use in schizophrenia, further investigating these hypotheses is imperative in determining possible therapeutic targets and treatment plans to decrease nicotine use. One sensory processing domain that is known to be altered in both schizophrenia and in populations that use nicotine: interoception.

Interoception is the ability to sense and interpret one’s internal bodily states, and is known to be impaired in various psychiatric conditions (Chen et al., 2021). Interoception contains distinct domains: interoceptive accuracy (IA) is how accurately one can sense and interpret their bodily signals, often tested through a heartbeat-detection test (Critchley and Garfinkel, 2017). Interoceptive sensibility (IS) is one’s subjective rating of their interoceptive ability, often tested using self-report measures such as the Multidimensional Assessment of Interoceptive Awareness (MAIA), a questionnaire with eight domains representing different facets of interoception (Mehling et al., 2018). Neurobiologically, the insular cortex is heavily implicated in interoceptive processing, serving as a cortical hub for signals from the periphery (Chen et al., 2021). Interoception is known to be altered in both populations with schizophrenia spectrum disorders (SSD) (Carrico et al., 2026; Pasciucco et al., 2025; Torregrossa et al., 2022) and in populations with nicotine use (Hina and Aspell, 2019; Mattioni et al., 2024; Mulder et al., 2025), though has yet to be studied in both populations simultaneously.

For individuals with psychosis, lower IA is reliably found during heartbeat-detection and other behavioral tasks (Ardizzi et al., 2016; Critchley et al., 2023; Jeganathan et al., 2025; Koreki et al., 2021; Torregrossa et al., 2022). Across seven studies that have examined IS in psychosis using the MAIA, there is much more variability in the findings (Carrico et al., 2026; Critchley et al., 2023; Damiani et al., 2023; Koreki et al., 2021; Narvaez et al., 2026; Salamone et al., 2025; Torregrossa et al., 2022). Many MAIA domains have been found to be both elevated and lowered in SSD individuals across these studies, though there is no definitive consensus, with many findings contradicting each other. Studies examining populations at high risk for psychosis with the MAIA have similarly nonunanimous findings (Barbato et al., 2021; Felsenheimer et al., 2025).

Interoception and addiction have been previously shown to be linked, as sensing bodily signals is a key process impacting craving. Craving and interoception even have shared neurobiological substrates in the insula (Droutman et al., 2015; Moran Santa Maria et al., 2015). In general, populations with substance use disorders tend to have lower IA, and IS is much more variable (Im et al., 2026). The literature on IA and IS in nicotine use specifically sparse. Two studies have shown lower IA in nicotine users (Hina and Aspell, 2019; Mattioni et al., 2024), and only one study examined IS using the MAIA (Hina and Aspell, 2019). Just two MAIA domains were studied, and no significant difference was found between nicotine users and non-users. Another study used another self-report measure of IS, the Body Perception Questionnaire, and found evidence for interoceptive dysfunction in nicotine users (Zhang et al., 2026).

Considering that altered interoception is common of psychosis and that altered interoception has large implications in craving and addiction, it is unknown if there are additive impairments in interoception both from diagnosis and nicotine use that might explain the high prevalence of nicotine use in schizophrenia. Therefore, it is plausible to question if interoception could be an important link between these two populations.

Additionally, emotion regulation and interoception are inextricably linked in the literature (Lazzarelli et al., 2024; Schuette et al., 2021; Zamariola et al., 2019). It has been proposed that poor interoceptive awareness makes an emotional state more difficult to identify, which then reduces one’s ability to regulate that emotion before it escalates. It has been found that people with lower interoceptive abilities were more likely to have issues in emotion regulation skills (Zamariola et al., 2019). Importantly, emotion dysregulation contributes to craving and nicotine dependence (Poormahdy et al., 2022), and nicotine use is often reported as a method of emotion regulation (Benowitz, 2010; Dulawa and Janowsky, 2019; Hall et al., 2015). Considering this, emotion regulation is another important variable to investigate when examining IS and may be able to determine if higher IS is associated with improved emotion regulation transdiagnostically.

The present study examines self-report IS through the MAIA in SSD populations and non-psychosis populations with and without nicotine use in a factorial design. As a primary aim, we investigated whether or not IS differs among these populations, and the relationships among nicotine use, psychosis diagnosis, and interoception. As a secondary aim, we will examine relationships between emotion regulation and interoception domains.

We hypothesize that there will be an additive, worsening effect of nicotine use on psychosis, such that the SSD + Nicotine group has the lowest IS and the Control + No Nicotine group has the highest IS. We also hypothesize that higher emotion regulation abilities will be associated with better IS on the MAIA.

## Methods

### Participants

Data came from 142 participants aged 18-65 enrolled in one of two studies that included individuals with and without psychotic disorders conducted at Vanderbilt University Medical Center (VUMC). One study contributed data from 59 participants, and the other from 83 participants. These 142 participants were separated into four subgroups based on nicotine use and psychosis diagnosis, consisting of 49 nicotine users with SSD (SSD + Nicotine), 32 control nicotine users without SSD (Control + Nicotine), 19 people with SSD who do not use nicotine (SSD + No Nicotine), and 42 controls without SSD who do not use nicotine (Control + No Nicotine). Participants in the SSD subgroups (N = 68) had a DSM-V diagnosis of schizophrenia or schizoaffective disorder, and control participants without SSD (N = 74) had no lifetime history of psychosis. Participants in the Nicotine subgroups were defined as participants who reported a lifetime history of nicotine use. Participants in the No Nicotine subgroups had never used nicotine. Both studies were approved by the VUMC Institutional Review Board and written informed consent was obtained from participants before participation. See further details in the Supplement.

### Assessments

#### The Multidimensional Assessment of Interoceptive Awareness (MAIA-2)

The MAIA-2 is among the most widely used self-report measures of interoceptive abilities, and was collected across all participants to examine IS (Mehling et al., 2018). This 37-item questionnaire contains eight domains: Noticing, Not Distracting, Not Worrying, Attention Regulation, Emotional Awareness, Self-Regulation, Body Listening, and Trusting. Participants self-reported interoceptive abilities for each item on a Likert Scale from 1-5 ranging from “Never” to “Always” and each domain was averaged from responses to corresponding questions. In general, higher scores indicate higher IS. See further details in the Supplement.

#### The Difficulties in Emotion Regulation Scale (DERS)

The DERS was collected in both studies to examine emotion regulation; however, each used different versions. One study used the DERS-16 and one used the DERS-18, and both versions are widely used and valid self-report measures to assess overall emotion regulation difficulties (Bjureberg et al., 2016; Victor and Klonsky, 2016). The DERS is also evaluated based on a Likert Scale from 1-5 ranging from “Almost Never” to “Almost Always”. Higher total scores indicate more emotion regulation difficulties, and therefore worse overall emotion regulation skills. To directly compare DERS total scores from both studies, values for each question were added, and then divided by the total number of questions to obtain an average value for each participant.

#### Nicotine Use

Self-reported substance use history was obtained for all participants, including current tobacco use and prior tobacco use. This history was used to determine participants that had either quit using nicotine, were currently using nicotine, or had never used nicotine. This information, along with their diagnoses, was then used to place participants in one of the four groups.

### Statistical Analysis

Chi-squared tests and ANOVA tests were used to compare demographic data including age, gender, race, psychiatric symptom scores, and chlorpromazine equivalents. To investigate a differential association of each interoceptive domain and nicotine for the diagnostic groups, we fit a linear model with MAIA domain as the outcome, and age, gender, CPZ equivalent, group, nicotine use, and the group by nicotine use interaction as fixed effects. These tests were Bonferroni corrected for multiple comparisons, across the eight domains. To investigate differential association between emotional regulation and nicotine use between groups, the same model was applied with DERS total score as the outcome. Then, a transdiagnostic linear model was run to determine the correlation between DERS total score and each of the MAIA domains, controlling for age, gender, and CPZ equivalents. Additionally, independent t-tests were run to determine main effects of group and nicotine use on both the MAIA domains and the DERS Total Score. Effect sizes are reported as partial eta-squared (η²p) for all analyses. All analyses were performed in RStudio (Version 4.5.1 (2025-06-13)).

## Results

A total of 142 participants provided data for analysis. There were no significant differences in age, sex, or race across the four groups tested (all *p* > 0.05, Table 1).

**Table 1.** Demographics.

|  | **SSD + Nicotine (n=49)** | **SSD + No Nicotine (n=19)** | **Control + Nicotine (n=32)** | **Control + No Nicotine (n=42)** | ***p* Value** |
|---|---|---|---|---|---|
| **Age, y, (SD)** | 32.37 (9.94) | 29.63 (6.94) | 35.84 (13.11) | 30.26 (7.39) | 0.064 |
| **Sex, n (% Female)** | 8 (16.3%) | 7 (36.8%) | 11 (34.4%) | 14 (33.3%) | 0.1534 |
| **Race, n (%)** |  |  |  |  | 0.0524 |
| American Indian/Alaska Native | 1 (2.0%) | 0 (0.0%) | 0 (0.0%) | 0 (0.0%) |  |
| Asian | 0 (0.0%) | 0 (0.0%) | 1 (3.1%) | 4 (9.5%) |  |
| Black or African American | 20 (40.8%) | 7 (36.8%) | 2 (6.2%) | 9 (21.4%) |  |
| Mexican | 0 (0.0%) | 0 (0.0%) | 1 (3.1%) | 0 (0.0%) |  |
| Multiracial | 2 (4.1%) | 1 (5.3%) | 2 (6.2%) | 3 (7.1%) |  |
| White | 26 (53.1%) | 11 (57.9%) | 26 (81.2%) | 26 (61.9%) |  |
| **Psychiatric Symptoms** |  |  |  |  |  |
| PANSS Total (SD) | 59.16 (13.55) | 53.79 (22.47) | - | - | 0.3797 |
| BPRS Total (SD) | 40.63 (12.01) | - | 29.60 (7.90) | - | **0.0001** |
| **CPZ Equivalents (SD)** | 224.65 (317.36) | 236.18 (303.42) | 14.06 (79.55) | 0.00 (0.00) | **< 0.0001<sup>1</sup>** |

BPRS: Brief Psychiatric Rating Scale; CPZ: chlorpromazine; PANSS: Positive and Negative Symptom Scale; SD: standard deviation.
<sup>1</sup> SSD + No Nicotine and Control + No Nicotine were significantly different, SSD + Nicotine and Control + No Nicotine were significantly different, SSD + Control and Control + Nicotine were significantly different, and SSD + Nicotine and Control + Nicotine were significantly different; Control + Nicotine and Control + No Nicotine were not significantly different and SSD + Nicotine and SSD + No Nicotine were not significantly different.

### An Interaction Exists between Nicotine Use and Diagnosis on Self-Regulation

We used a linear model to test for an interaction effect of group and nicotine use on each of the MAIA domains, controlling for age, gender, and CPZ equivalents (Figure 1; Table 2). In this model, after controlling for multiple comparisons, Self-Regulation had a significant interaction effect (F(1, 135) = 7.945, *p* = 0.0055, *p_adj_* = 0.044, η²p = 0.06). We ran Bonferroni-adjusted post-hoc t-tests to determine the directionality of this interaction (Supplemental Table 2). The SSD + Nicotine group had higher Self-Regulation scores when compared to the Control + Nicotine group, though this failed to reach significance (t(79) = -2.4402, *p* = 0.01692, *p_adj_* = 0.06768). Additionally, the SSD + Nicotine group had higher Self-Regulation scores when compared to the SSD + No Nicotine group, also failing to reach significance (t(66) = -2.1974, *p* = 0.03151, *p_adj_*= 0.12604). There was no significant difference between the SSD + No Nicotine and the Control + No Nicotine groups (t(69) = 1.6812, *p* = 0.09801, *p_adj_* = 0.39204), and between the Control + Nicotine and the Control + No Nicotine groups (t(72) = 1.7869, *p* = 0.07816, *p_adj_*= 0.31264). Therefore, this interaction seems to be driven by higher Self-Regulation scores in the SSD + Nicotine group. There were no significant interaction effects across the other seven MAIA domains (all *p_adj_* > 0.05).

**Figure 1.**
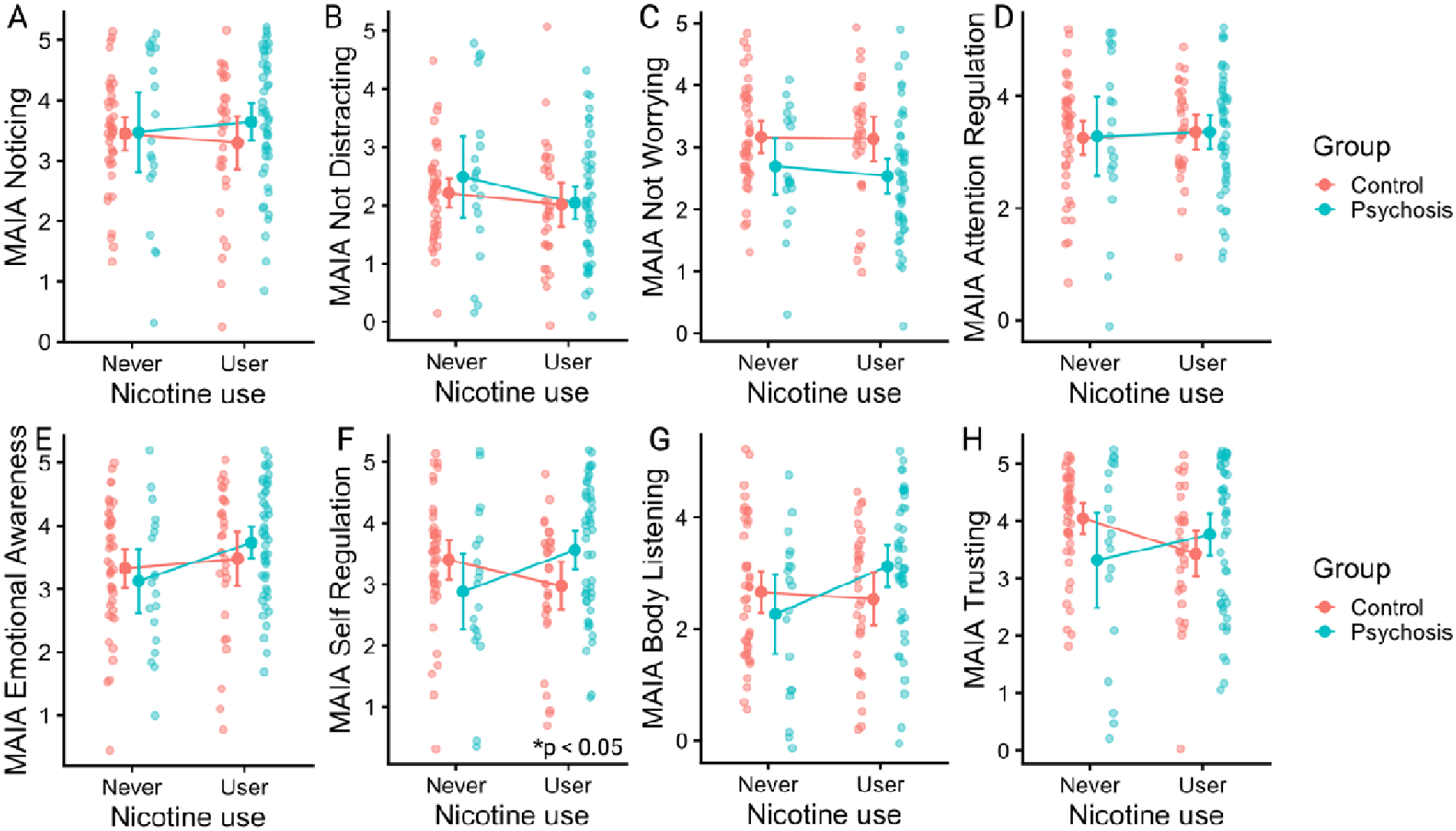
MAIA Domains Predicted by a Nicotine Use by Group Interaction. We ran a linear model to predict each MAIA domain by a nicotine use by group interaction while controlling for age, gender, and CPZ equivalents. There was a significant group by nicotine use interaction for the Self-Regulation domain (*p* = 0.0055, *p_adj_* = 0.044, Figure 1F). All other domains were not significant (all *p_adj_* > 0.05, Figure 1A, 1B, 1C, 1D, 1E, 1G, 1H). Self-Regulation, Emotional Awareness, and Body Listening all showed the same pattern, with the SSD + Nicotine group having the highest IS and the SSD + No Nicotine having the lowest IS.

**Table 2.** MAIA Sub Scores Nicotine Use * Group Interaction.

| Outcome | Predictor | Sum Sq | Statistic | df | *p* | Bonferroni-corrected *p* | Effect Size (η<sup>2</sup>p) |
|---|---|---|---|---|---|---|---|
| MAIA Noticing | Group * Nicotine Use | 1.108 | 0.9127 | 1 | 0.3411 | 1 | 0.0067 |
| MAIA Not Distracting | Group * Nicotine Use | 0.586 | 0.5728 | 1 | 0.4505 | 1 | 0.0042 |
| MAIA Not Worrying | Group * Nicotine Use | 0.297 | 0.3585 | 1 | 0.5503 | 1 | 0.0027 |
| MAIA Attention Regulation | Group * Nicotine Use | 0.188 | 0.1815 | 1 | 0.6708 | 1 | 0.0013 |
| MAIA Emotional Awareness | Group * Nicotine Use | 2.020 | 2.0771 | 1 | 0.1518 | 1 | 0.02 |
| MAIA Self-Regulation | Group * Nicotine Use | 9.313 | 7.9449 | 1 | **0.0055** | **0.044** | 0.06 |
| MAIA Body Listening | Group * Nicotine Use | 7.417 | 4.4147 | 1 | 0.0375 | 0.2999 | 0.03 |
| MAIA Trusting | Group * Nicotine Use | 7.134 | 5.1035 | 1 | 0.0255 | 0.2038 | 0.04 |

MAIA: Multidimensional Assessment of Interoceptive Awareness; Sum Sq: Sum of Squares

Following this, we ran Bonferroni-adjusted independent t-tests to assess for the main effects of nicotine use and group separately (Supplemental Table 3). Nicotine use status did not reveal group differences in any of the eight domains (all *p_adj_* > 0.05). SSD was associated with lower Not Worrying domain scores (t(140) = 3.7210, *p* = 0.0003, *p_adj_*= 0.0024, η²p = 0.09), suggesting that participants with SSD tended to be more concerned by their negative bodily sensations when compared to the control participants.

### An Interaction Exists Between Nicotine Use and Diagnosis on Emotion Regulation

A linear model was run to determine if there was an interaction effect of group and nicotine use on the DERS total score (Figure 2; Table 3). A significant interaction was found (F(1, 133) = 4.2342, *p* = 0.0416, η²p = 0.03). Following this, we performed Bonferroni-adjusted post-hoc t-tests to determine the directionality of this interaction (Supplemental Table 4). The Control + Nicotine group had higher DERS Total Scores when compared to the Control + No Nicotine group (t(71) = -3.4009, *p* = 0.001129, *p_adj_* = 0.004516). Secondly, the SSD + No Nicotine group had significantly higher DERS Total Scores when compared to the Control + No Nicotine group (t(59) = -3.002, *p* = 0.00634, *p_adj_* = 0.02536). The SSD + Nicotine group and the Control + Nicotine group were not significantly different (t(77) = -1.0276, *p* = 0.3074, *p_adj_*> 1). The SSD + No nicotine and the SSD + Nicotine group were not significantly different (t(65) = 0.58052, *p* = 0.5636, *p_adj_*> 1). Considering these findings, the interaction seems to be driven by worse emotion regulation in the Control + Nicotine group and the SSD + No Nicotine group.

**Figure 2.**
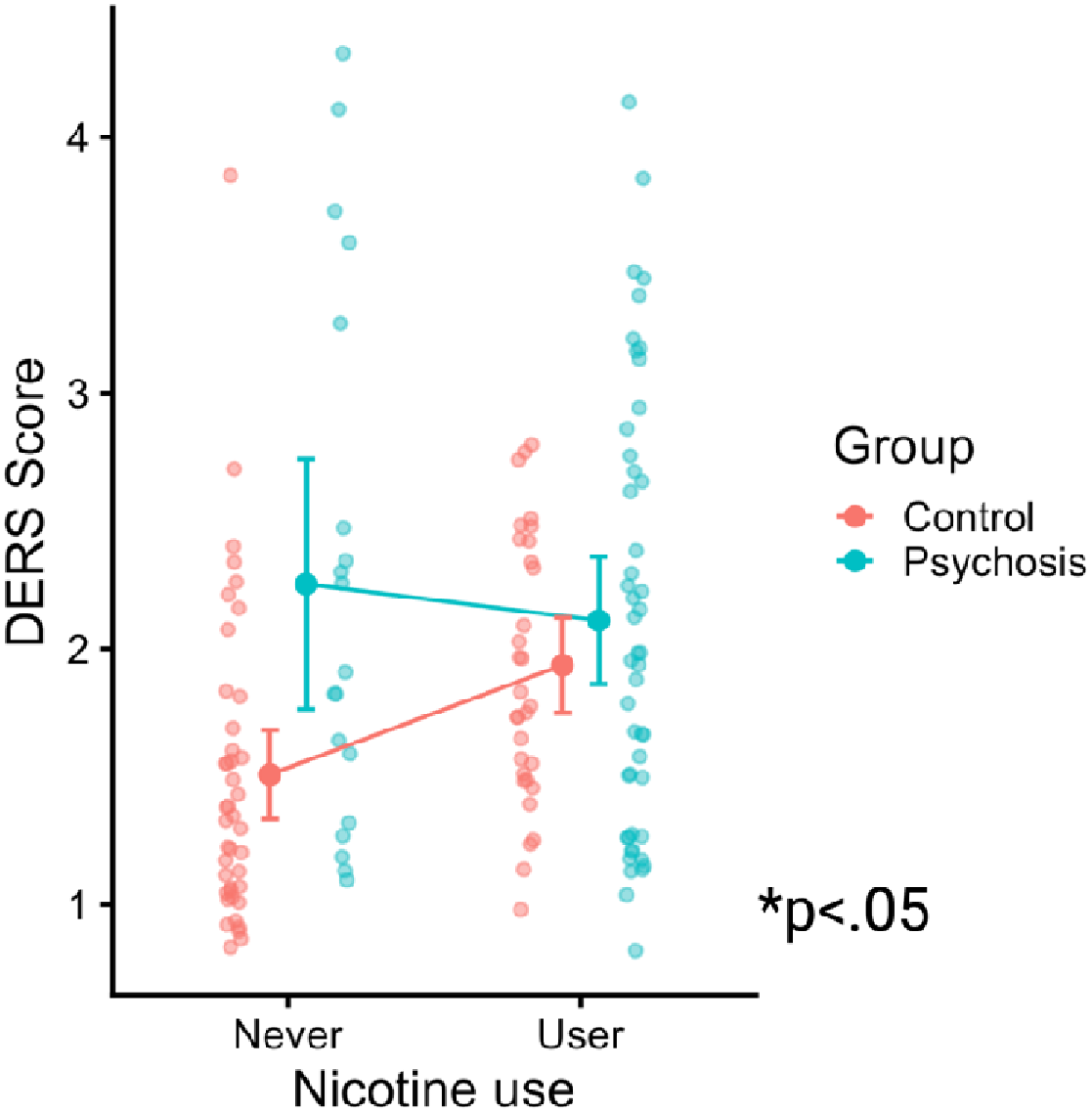
DERS Total Score Predicted by a Nicotine Use by Group Interaction. We ran a linear model to predict the DERS Total Score by a nicotine use by group interaction while controlling for age, gender, and CPZ equivalents. There was a significant group by nicotine use interaction for DERS Total Score (*p* = 0.0416). The Control + No Nicotine group had the least emotion regulation difficulties, and the SSD + No Nicotine group had the most emotion regulation difficulties.

**Table 3.**
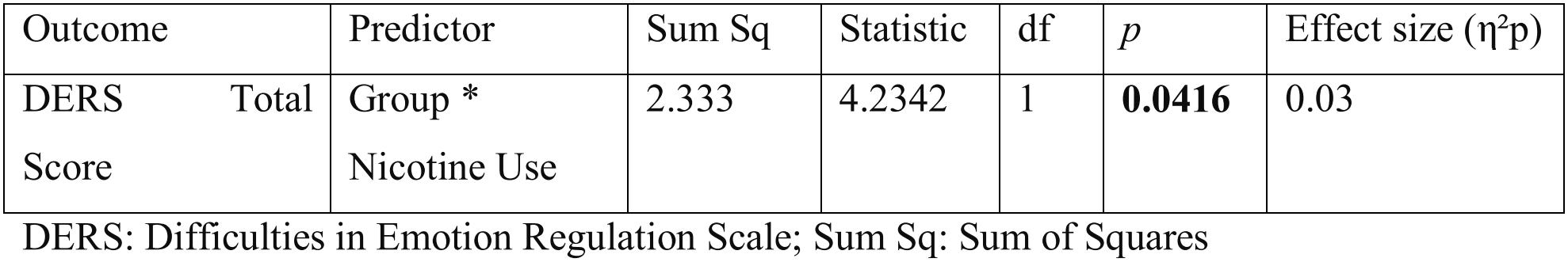
DERS Nicotine Use * Group Interaction.

| Outcome | Predictor | Sum Sq | Statistic | df | *p* | Effect size (η<sup>2</sup>p) |
|---|---|---|---|---|---|---|
| DERS Total Score | Group * Nicotine Use | 2.333 | 4.2342 | 1 | **0.0416** | 0.03 |

DERS: Difficulties in Emotion Regulation Scale; Sum Sq: Sum of Squares

Independent t-tests were performed to test for main effects of nicotine use and group separately (Supplemental Table 5). DERS Total Score was significantly lower in the No Nicotine participants (t(138) = -2.3052, *p* = 0.02264, η²p = 0.09), indicating that non nicotine users had better emotion regulation skills compared to nicotine users. Additionally, the SSD group had significantly higher DERS Total Scores (t(138) = -3.6488, *p* = 0.0003727, η²p = 0.08). Therefore, participants with SSD had worse emotion regulation when compared to controls.

### IS is Associated with Emotion Regulation

In a model predicting DERS Total Score by each of the MAIA domains based on the domain score, age, and gender, Noticing (Estimate = -0.1883, t(135) = -3.152, *p* = 0.0020, *p_adj_* = 0.0160, η²p = 0.07), Not Worrying (Estimate = -0.2901, t(135) = -4.423, *p* < 0.0001, *p_adj_* = 0.0002, η²p = 0.13), Attention Regulation (Estimate = -0.2980, t(135) = -4.867, *p* < 0.0001, *p_adj_* < 0.0001, η²p = 0.15), Self-Regulation (Estimate = -0.2507, t(135) = -4.434, *p* < 0.0001, *p_adj_* = 0.0002, η²p = 0.13), and Trusting (Estimate = -0.2911, t(135) = -5.826, *p* < 0.0001, *p_adj_* < 0.0001, η²p = 0.20) were all significant predictors (Figure 3; Table 4). Each of these correlations showed that as MAIA domain scores increased, DERS total scores decreased. Not Distracting (Estimate = -0.1211, t(135) = -1.864, *p* = 0.0645, *p_adj_* = 0.5160, η²p = 0.03), Emotional Awareness (Estimate = -0.0657, t(135) = -0.984, *p* = 0.3270, *p_adj_* < 1, η²p = 0.0071), and Body Listening (Estimate = -0.1189, t(135) = 2.390, *p* = 0.0182, *p_adj_* = 0.1456, η²p = 0.04) were not significant predictors of DERS Total Score.

**Figure 3.**
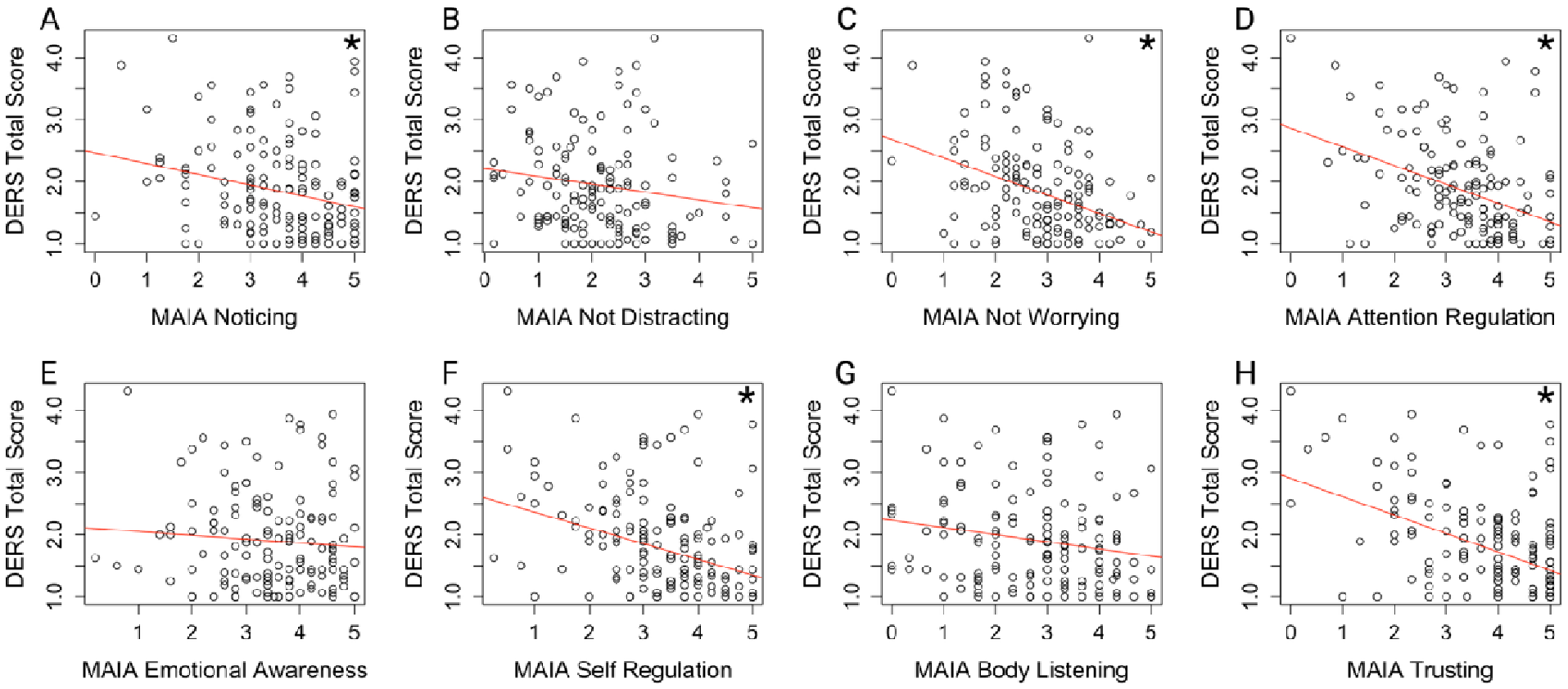
DERS Total Score Predicted by MAIA Domains. A linear model was run to predict DERS Total Score from each MAIA domain. Five out of the eight domains were significantly predictive: Noticing, Not Worrying, Attention Regulation, Self-Regulation, and Trusting (all *p_adj_* < 0.05, Figure 3A, 3C, 3D, 3F, 3H). Not Distracting, Emotional Awareness, and Body Listening were not significantly predictive (all *p_adj_* > 0.05, Figure 3B, 3E, 3G). For all significant domains, as DERS Total Score decreased, MAIA scores increased. Therefore, better emotion regulation is associated with better IS.

**Table 4.**
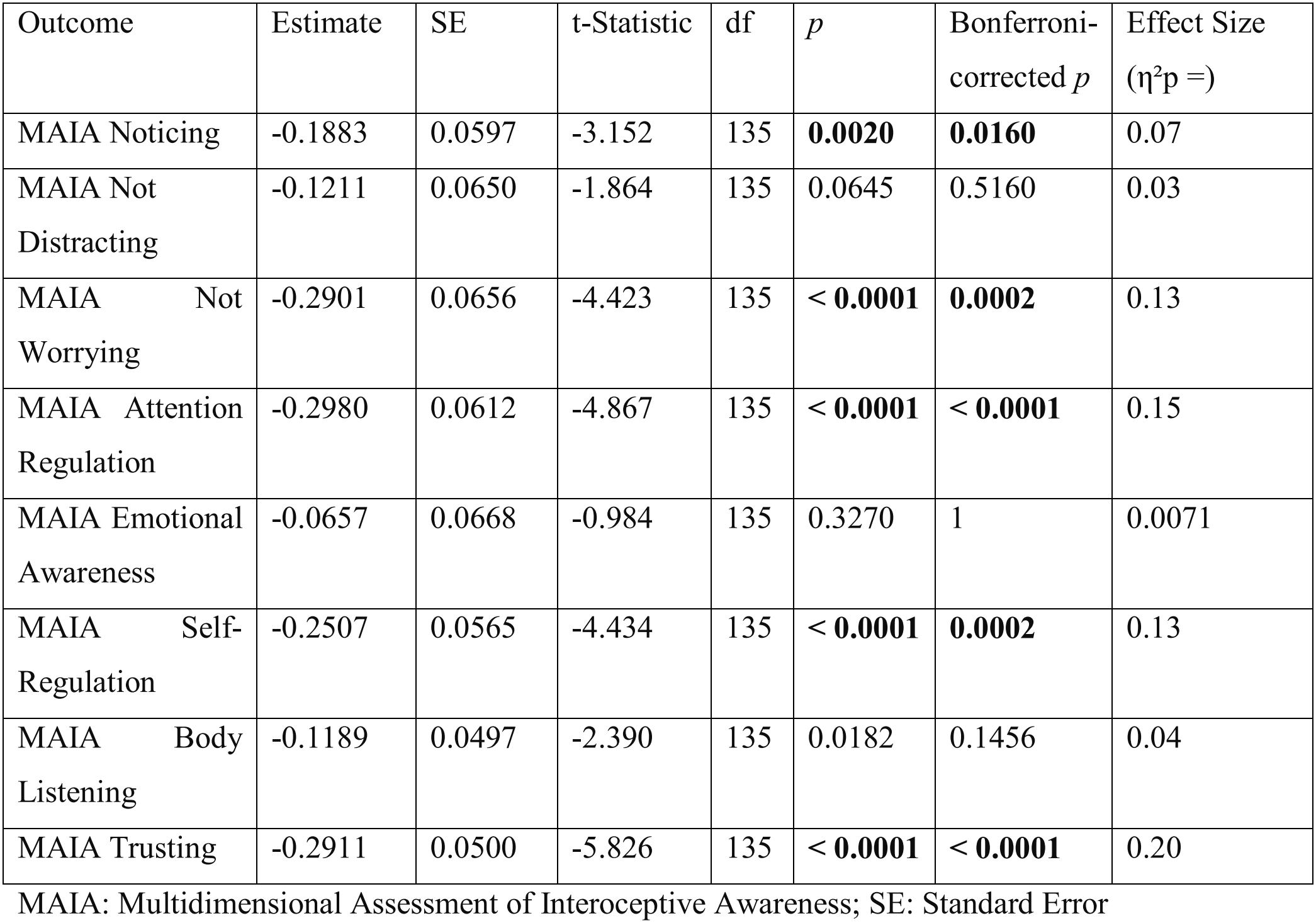
DERS x MAIA Sub Scores Correlation.

| Outcome | Estimate | SE | t-Statistic | df | *p* | Bonferroni-corrected *p* | Effect Size (η²p =) |
|---|---|---|---|---|---|---|---|
| MAIA Noticing | -0.1883 | 0.0597 | -3.152 | 135 | **0.0020** | **0.0160** | 0.07 |
| MAIA Not Distracting | -0.1211 | 0.0650 | -1.864 | 135 | 0.0645 | 0.5160 | 0.03 |
| MAIA Not Worrying | -0.2901 | 0.0656 | -4.423 | 135 | **< 0.0001** | **0.0002** | 0.13 |
| MAIA Attention Regulation | -0.2980 | 0.0612 | -4.867 | 135 | **< 0.0001** | **< 0.0001** | 0.15 |
| MAIA Emotional Awareness | -0.0657 | 0.0668 | -0.984 | 135 | 0.3270 | 1 | 0.0071 |
| MAIA Self-Regulation | -0.2507 | 0.0565 | -4.434 | 135 | **< 0.0001** | **0.0002** | 0.13 |
| MAIA Body Listening | -0.1189 | 0.0497 | -2.390 | 135 | 0.0182 | 0.1456 | 0.04 |
| MAIA Trusting | -0.2911 | 0.0500 | -5.826 | 135 | **< 0.0001** | **< 0.0001** | 0.20 |

MAIA: Multidimensional Assessment of Interoceptive Awareness; SE: Standard Error

## Discussion

Nicotine use has major consequences in all populations, and the increased prevalence of nicotine use among those with psychotic disorders is particularly concerning (Chapman et al., 2009; Olfson et al., 2015). It is imperative that this relationship is investigated and understood to better inform treatment for both SSD and co-occurring nicotine use. As interoception is known to be altered in both psychosis and nicotine use, our factorial design to determine the relationships between IS, nicotine use, and psychosis diagnosis advances research one step further to this goal.

First, we investigated differences in IS between participants with SSD and controls. On only one domain, Not Worrying, we observed that individuals with psychosis had lower scores, indicating more distress about sensations of pain or discomfort, compared to controls. (Mehling et al., 2018) While it may be expected that individuals with SSD would experience higher levels of worry due to symptoms of psychosis, such as suspiciousness and paranoia, the current literature is mixed. Not Worrying was found to be higher in psychosis populations in one study (Damiani et al., 2023), lower in three studies (Carrico et al., 2026; Salamone et al., 2025; Torregrossa et al., 2022), and not different in three studies (Critchley et al., 2023; Koreki et al., 2021; Narvaez et al., 2026). One study examining populations at high risk for psychosis also found lower Not Worrying scores relative to controls (Barbato et al., 2021). Considering these mixed findings, the knowledge of the relationship between psychosis and the Not Worrying domain is still uncertain, but there is evidence to suggest that lower Not Worrying scores are present in psychosis populations.

We next sought to investigate if there was an interaction between psychosis diagnosis and nicotine use history on interoceptive awareness. Sure enough, we observed an interactive effect on Self-Regulation such that the SSD + Nicotine group had the highest scores, while the SSD + No Nicotine had the lowest scores, counter to our hypotheses. This pattern was also found in the domains Emotional Awareness and Body Listening, though these did not survive correction for multiple comparisons. The domains Self-Regulation, Emotional Awareness, and Body Listening were all found to be significantly higher in psychosis participants in one study (Damiani et al., 2023) and not significantly different in the other six studies that examined the MAIA (Carrico et al., 2026; Critchley et al., 2023; Koreki et al., 2021; Narvaez et al., 2026; Salamone et al., 2025; Torregrossa et al., 2022). Across these seven studies, these three domains seem to have similar trends in individuals with psychosis. All three of these domains focus on one’s ability to recognize bodily signals and emotional states and therefore regulate them.

As it is known that the majority of individuals with schizophrenia use nicotine, and that the SSD + Nicotine group had the highest MAIA scores in these three domains in the current study, it follows that these domains are either elevated or not significantly different in other studies testing individuals with psychosis against healthy controls. This indicates that the SSD + Nicotine group had better interoceptive sensibility than the SSD + No Nicotine group. However, the directionality of this relationship cannot be determined in our cross-sectional study. One possibility is that nicotine itself improves interoceptive sensibility, while another explanation is that individuals with higher interoceptive sensibility are drawn to use nicotine. It is well-established that emotion dysregulation contributes to craving and perpetuates nicotine dependence (Poormahdy et al., 2022). It is also well-known that nicotine use serves as a method of emotion regulation to manage disturbances in mood, anxiety, stress, and craving (Benowitz, 2010; Dulawa and Janowsky, 2019; Hall et al., 2015). Therefore, it is possible that repeated nicotine use (and its alleviation of physical symptoms of craving and withdrawal) is associated with improved interoceptive sensibility and better emotion regulation. These potentially beneficial effects of nicotine use are important to consider for smoking cessation in this population and underscore the role of other interventions that may also improve interoceptive sensibility and provide alternative methods of emotion regulation, such as deep breathing, mindfulness, or progressive muscle relaxation.

When examining a potential neural mechanism for the relationship between nicotine use and psychosis, this new-found information could lend support to the hypothesis that there is evidence to suggest additional neural effects of nicotine in schizophrenia. Nicotine reduces the hyperconnectivity of the Default Mode Network (DMN) in schizophrenia, but does not affect DMN connectivity in non-psychosis controls (Bai et al., 2026; Ward et al., 2022). Furthermore, administration of transcranial magnetic stimulation (TMS) to the DMN reduces craving in individuals with psychosis (Ward et al., 2026a; Ward et al., 2026b). The DMN is also implicated in interoception, especially when looking at craving in nicotine use (Caryn Lerman et al., 2014; Ding and Lee, 2013; Moran Santa Maria et al., 2015; Regner et al., 2019). The current study showed a group and nicotine use interaction on IS, such that participants with SSD and nicotine use had the highest IS and that participants with SSD and without nicotine use had the lowest IS. This could further support the idea that nicotine use is normalizing DMN connectivity in the brain, improving IS by allowing it to function normally. As the interaction also showed that Control participants with nicotine use had lower IS when compared to Control participants without nicotine use, it is clear that nicotine seems to have effects in schizophrenia that it does not have in controls.

Interestingly, we did not find any main associations between nicotine use and any of the MAIA domains. This may be due to the difference in nicotine’s effect on the brain between psychosis populations and non-psychosis populations. This is consistent with the sparse literature available on this topic, with the only study that used the MAIA, which only examined Noticing and Attention Regulation, finding no significant difference between nicotine users and non-users (Hina and Aspell, 2019). Moreover, the current data indicates that nicotine has opposing relationships with some of the MAIA domains when comparing psychosis versus non psychosis groups. This is also supported in the literature, where it has been found the brain connectivity is affected by nicotine differently in psychosis and non-psychosis populations (Bai et al., 2026; Ward et al., 2022). Therefore, if the nicotine use is possibly increasing IS in the SSD + Nicotine group but decreasing IS in the Control + Nicotine group, then our non-significant results could signify these contrasting results nullifying each other.

The current study also found that five out of the eight MAIA domains were significantly associated with DERS total scores. These results show that as IS increases, so do emotion regulation abilities. In the literature, interoception and emotion regulation are inextricably linked, and emotion regulation seems to be an important behavioral component of interoception (Lazzarelli et al., 2024; Schuette et al., 2021; Zamariola et al., 2019). This may suggest that emotion regulation skills are particularly relevant MAIA domains such as Self-Regulation. The relationships between interoception and emotion regulation show that having higher IS seems to be a positive trait for both psychosis and non-psychosis populations. Thus, improving emotion regulation may have therapeutic benefits as improving emotion regulation may increase interoception. Along with brain-based treatments that may target interoception directly, such as brain stimulation, psychotherapy that targets emotion regulation could indirectly improve interoception as well.

Our study has several strengths. Ours was the first to use a factorial design to study the effect of nicotine use and psychosis diagnosis on IS. The noted issue of co-occurring nicotine use and SSD implores research to investigate all possible gaps to explain it, and this research begins to fill this gap. Examining these populations together allows us to parse relationships that previous studies may have been unable to capture. This was also the first study to test the full MAIA in populations that use nicotine, adding to the limited IS literature in nicotine use disorder. Additionally, the non-psychosis controls who used nicotine may have had other psychiatric diagnoses. This is most representative of the general population with nicotine use disorders, giving a more generalizable and realistic sample.

However, our findings have several important limitations. This study was limited by a relatively small sample size. Data on quantity of nicotine use was not collected in both samples and therefore could not be tested. Therefore, it is possible that this effect is different based on severity of nicotine dependence and amount of nicotine use. In addition, a psychiatric control group also adds in potential confounding variables that may have impacted a difference between the Control groups. Future research is needed to differentiate healthy controls, psychiatric controls, and psychosis populations to determine psychosis-specific differences in interoception. Additionally, nicotine use must be further researched in both psychosis and healthy populations to determine the effect of nicotine on interoception in these populations separately. Furthermore, this study should be conducted again in a larger population to determine if these findings are reliable, and adding in measures of IA and interoceptive awareness may provide a more well-rounded picture of interoception as a whole.

## Conclusion

In summary, this is the first factorial design study to investigate associations between psychosis diagnosis and nicotine use on IS. We found that among participants with SSD, nicotine use was associated with better IS in the domain of Self-Regulation, while the opposite was true in individuals without SSD. Given the devastating effects of nicotine use in psychosis populations, our findings suggest interoceptive and emotion regulation skills may be potential treatment targets to reduce nicotine use in people with psychosis.

## Data Availability

All data produced in the present study are available upon reasonable request to the authors.

## Acknowledgements

The authors have no acknowledgements.

