## Supplementary Materials for "Investigating the Effects of Schizophrenia and Nicotine Use on Interoceptive Sensibility: Examining the Multi-Dimensional Assessment of Interoceptive Awareness"

**SUPPLEMENT**

**Methods**

*Participants*

Participant data included in this study were derived from one of two studies at Vanderbilt University Medical Center (VUMC).

The first study was a transcranial magnetic stimulation (TMS) clinical trial for nicotine use in individuals with psychosis (“K23;” (NCT06389266)). The data used for this study was collected at baseline and before any TMS intervention. In this study, 90 individuals aged 18-65 years who use nicotine were enrolled. Participants were recruited into two groups: 1) schizophrenia and 2) non-psychosis control. Individuals in the schizophrenia group had a diagnosis of schizophrenia or schizoaffective disorder (n=31) confirmed by the Structured Clinical Interview for the DSM-5 (SCID) (First et. al, 2015) and clinical information obtained from outpatient psychiatric providers. Individuals in the non-psychosis control group (n=32) had no lifetime history of psychosis confirmed by DSM-V SCID Part B (First et. al, 2015). For one month prior to enrollment, individuals received outpatient care, with no hospitalizations or changes to their psychiatric medication regimens. All individuals were excluded if they had DSM-V intellectual disability, substance use disorder (other than nicotine) in the past three months confirmed by DSM-V SCID Part E, a progressive or genetic neurologic disorder, history of significant head trauma, history of seizures or neurosurgical procedures, implanted devices, gross organic pathology on neuroimaging, contraindications to MRI or TMS, or current pregnancy. All participants provided written informed consent in accordance with the VUMC Institutional Review Board (IRB #221550).

The remaining participant data was collected through the Body Awareness in Schizophrenia study (“BAIS”). 91 participants completed this cross-sectional study from January 2024 to March 2025: 45 with schizophrenia-spectrum disorders (SZ; schizophrenia n=32, schizophreniform disorder n=8, schizoaffective disorder n=5) confirmed via SCID and 46 matched healthy controls (HC) screened to be free of all psychopathology with SCID. Antipsychotic dosage for SZ participants was standardized to chlorpromazine equivalents. All participants were aged 18–50 years, had no neurologic disorders, and had normal or corrected-to-normal vision. All participants provided written informed consent under a protocol approved by the VUMC Institutional Review Board (IRB #231058). The BAIS study had additional exclusion criteria including age under 18 years or over 50 years; estimated premorbid IQ less than 70 based on the Wechsler Test of Adult Reading; history of significant head trauma, medical illness, or central nervous system disorder; pregnancy or lactation; substance use disorder within the last one month for psychosis participants; MRI contraindicators; and inability to communicate in English.

*Assessments*

The Multidimensional Assessment of Interoceptive Awareness (MAIA-2)

The MAIA contains eight domains that each focus on a specific area of interoceptive sensibility. Noticing measures the most basic element of body awareness and covers the awareness of all types of body sensations (Mehling et al., 2018). Not Distracting captures one’s ability to not ignore any bodily sensations of discomfort. Not Worrying measures how much one can feel pain or discomfort without worrying about the sensation. Attention Regulation focuses on one’s ability to maintain attention on body sensations, even in the presence of distraction. Emotional Awareness captures one’s recognition of the connection between emotional states and body sensations. Self-Regulation measures one’s ability to use body sensations to calm and regulate mental distress. Body Listening includes how one actively listens to their body and its sensations for insight. Trusting captures the extent to which one finds their body as a safe, trustworthy, and reliable place. Average scores for each domain were obtained for each participant.

Psychiatric Symptoms

Psychiatric symptoms were assessed using the Brief Psychiatric Rating Scale - Expanded Version (BPRS-E) (Lukoff et al., 1986) in one study and the Positive and Negative Syndrome Scale (PANSS) (Kay et al., 1987) in the other. Both of these measures are validated, interviewer-administered questionnaires to assess common symptoms of psychotic disorders, though these were not directly compared (Kay et al., 1987; Lukoff et al., 1986).

**Results**

**Supplement Table 1: Demographics Separated by Group and Original Study**

|  | **SSD +**  **K23**  **(n=30)** | **SSD +**  **BAIS**  **(n=36)** | **Control +**  **K23**  **(n=26)** | **Control +**  **BAIS**  **(n=48)** | **p Value** |
| --- | --- | --- | --- | --- | --- |
| **Age, y, (SD)** | 33.03 (11.56) | 30.47 (6.83) | 37.31 (13.85) | 30.17 (7.26) | **0.0150^1^** |
| **Sex, n (% Female)** | 5 (16.7%) | 10 (26.3%) | 10 (38.5%) | 15 (31.2%) | 0.3065 |
| **Race, n (%) 0.01151^2^** | | | | | |
| American Indian/Alaska Native | 1 (3.3%) | 0 (0.0%) | 0 (0.0%) | 0 (0.0%) |  |
| Asian | 0 (0.0%) | 0 (0.0%) | 0 (0.0%) | 5 (10.4%) |  |
| Black or African American | 12 (40.0%) | 15 (39.5%) | 2 (7.7%) | 9 (18.8%) |  |
| Mexican | 0 (0.0%) | 0 (0.0%) | 1 (3.8%) | 0 (0.0%) |  |
| Multiracial | 2 (6.7%) | 1 (2.6%) | 2 (7.7%) | 3 (6.2%) |  |
| White | 15 (50.0%) | 22 (57.9%) | 21 (80.8%) | 31 (64.6%) |  |
| **Psychiatric Symptoms** | | | | | |
| PANSS Total (SD) | - | 56.47 (18.50) | - | - | - |
| BPRS Total (SD) | 40.63 (12.01) | - | 29.60 (7.90) | - | **0.0001** |
| **CPZ Equivalents (SD)** | 214.17 (348.75) | 238.69 (282.66) | 17.31 (88.25) | 0.00 (0.00) | **< 0.0001^3^** |

BPRS: Brief Psychiatric Rating Scale; CPZ: chlorpromazine; PANSS: Positive and Negative Symptom Scale; SD: standard deviation.

^1^ For age, post hoc analyses showed that Control + K23 participants were significantly older than Control + BAIS participants, and SSD + BAIS participants were significantly younger than Control + K23 participants.

^2^ Standardized residuals indicate that White participants were overrepresented in the Control + K23 group, Mexican participants were overrepresented in the Control + K23 Group, Black or African American participants were over represented in the SSD + BAIS group and underrepresented in the Control + K23 group, and Asian participants were overrepresented in the Control + BAIS group.

^3^ For CPZ equivalents, post hoc analyses showed that SSD + BAIS participants had significant higher values than Control + BAIS participants, SSD + K23 participants had significantly higher values than Control + BAIS participants, SSD + BAIS participants had significant higher values than Control + K23 participant, and SSD + K23 participants had significantly higher values than Control + K23 participants. Control + K23 and Control + BAIS were not significantly different and SSD + K23 and SSD + BAIS were not significantly different.

**Supplement Table 2: Post-Hoc T-tests for MAIA Self-Regulation**

| Group 1 | Group 2 | 95% CI | t-Statistic | df | p | Bonferroni-corrected p |
| --- | --- | --- | --- | --- | --- | --- |
| SSD + Nicotine | Control + Nicotine | [-1.07, -0.11] | -2.4402 | 79 | **0.01692** | 0.06768 |
| SSD + No Nicotine | Control + No Nicotine | [-0.10, 1.13] | 1.6812 | 59 | 0.09801 | 0.39204 |
| Control + Nicotine | Control + No Nicotine | [-0.05, 0.93] | 1.7869 | 72 | 0.07816 | 0.31264 |
| SSD + Nicotine | SSD + No Nicotine | [-1.27, -0.06] | -2.1974 | 66 | **0.03151** | 0.12604 |

CI: Confidence Interval; MAIA: Multidimensional Assessment of Interoceptive Awareness; SSD: Schizophrenia Spectrum Disorder

**Supplement Table 3: Independent T-tests Assessing MAIA Domains by Group and Nicotine Use**

| Outcome | Predictor | 95% CI | t-Statistic | df | p | Bonferroni-corrected p |
| --- | --- | --- | --- | --- | --- | --- |
| MAIA Noticing | | | | | | |
|  | Group | [-0.62, 0.11] | -1.3917 | 140 | 0.1662 | >1 |
|  | Nicotine Use | [-0.42, 0.32] | -0.2741 | 140 | 0.7844 | >1 |
| MAIA Not Distracting | | | | | | |
|  | Group | [-0.38, 0.29] | -0.2715 | 140 | 0.7864 | >1 |
|  | Nicotine Use | [-0.06, 0.61] | 1.6035 | 140 | 0.1111 | 0.8888 |
| MAIA Not Worrying | | | | | | |
|  | Group | [0.27, 0.87] | 3.7210 | 140 | **0.0003** | **0.0024** |
|  | Nicotine Use | [-0.07, 0.56] | 1.5157 | 140 | 0.1319 | >1 |
| MAIA Attention Regulation | | | | | | |
|  | Group | [-0.38, 0.30] | -0.2376 | 140 | 0.8125 | >1 |
|  | Nicotine Use | [-0.44, 0.25] | -0.5218 | 140 | 0.6026 | >1 |
| MAIA Emotional Awareness | | | | | | |
|  | Group | [-0.50, 0.17] | -0.9664 | 140 | 0.3355 | >1 |
|  | Nicotine Use | [-0.70, -0.03] | -2.1686 | 140 | 0.0318 | 0.2544 |
| MAIA Self-Regulation | | | | | | |
|  | Group | [-0.52, 0.21] | -0.8242 | 140 | 0.4112 | >1 |
|  | Nicotine Use | [-0.45, 0.29] | -0.4210 | 140 | 0.6744 | >1 |
| MAIA Body Listening | | | | | | |
|  | Group | [-0.71, 0.15] | -1.2906 | 140 | 0.1990 | >1 |
|  | Nicotine Use | [-0.78, 0.09] | -1.5833 | 140 | 0.2256 | >1 |
| MAIA Trusting | | | | | | |
|  | Group | [-0.26, 0.55] | 0.7184 | 140 | 0.4737 | >1 |
|  | Nicotine Use | [-0.20, 0.61] | 0.9820 | 140 | 0.3278 | >1 |

CI: Confidence Interval; MAIA: Multidimensional Assessment of Interoceptive Awareness

**Supplement Table 4: Post-hoc T-tests for DERS Total Score**

| Group 1 | Group 2 | 95% CI | t-Statistic | df | p | Bonferroni-corrected p |
| --- | --- | --- | --- | --- | --- | --- |
| SSD + Nicotine | Control + Nicotine | [-0.52, 0.16] | -1.0276 | 77 | 0.3074 | >1 |
| SSD + No Nicotine | Control + No Nicotine | [-1.15, -0.34] | -3.6961 | 59 | **0.0004816** | **0.0019264** |
| Control + Nicotine | Control + No Nicotine | [-0.68, -0.17] | -3.3512 | 71 | **0.001292** | **0.005168** |
| SSD + Nicotine | SSD + No Nicotine | [-0.35, 0.63] | 0.58052 | 65 | 0.5636 | >1 |

CI: Confidence Interval; DERS: Difficulties in Emotion Regulation Scale; SSD: Schizophrenia Spectrum Disorder

**Supplement Table 5: Independent T-tests Assessing DERS Total Score by Nicotine Use and Group**

| Outcome | Predictor | 95% CI | t-Statistic | df | p |
| --- | --- | --- | --- | --- | --- |
| DERS Total Score | Group | [-0.71, -0.21] | -3.6488 | 138 | **0.0003727** |
|  | Nicotine Use | [-0.56, -0.04] | -2.3052 | 138 | **0.02264** |

CI: Confidence Interval; DERS: Difficulties in Emotion Regulation Scale

**Supplement Table 6: DERS by MAIA Domains * Nicotine Use * Group Interaction**

| Outcome | Sum Sq | Statistic | df | p |
| --- | --- | --- | --- | --- |
| MAIA Noticing | 0.537 | 1.0798 | 1 | 0.3007 |
| MAIA Not Distracting | 1.310 | 2.4475 | 1 | 0.1202 |
| MAIA Not Worrying | 0.917 | 1.8406 | 1 | 0.1773 |
| MAIA Attention Regulation | 1.159 | 2.5829 | 1 | 0.1105 |
| MAIA Emotional Awareness | 0.113 | 0.2109 | 1 | 0.6469 |
| MAIA Self-Regulation | 1.310 | 2.8331 | 1 | 0.0948 |
| MAIA Body Listening | 0.197 | 0.3802 | 1 | 0.5386 |
| MAIA Trusting | 1.659 | 3.8990 | 1 | 0.0505 |

MAIA: Multidimensional Assessment of Interoceptive Awareness; Sum Sq: Sum of Squares
